# Veteran-led social prescribing: Insights from an armed forces demonstrator in England

**DOI:** 10.64898/2026.12.29.26371669

**Authors:** Mariyana Schoultz, Jill Wales, Matthew Kiernan, Lucia Rehackova

## Abstract

**Background:** Social prescribing enables health and care practitioners to connect individuals with non-clinical community support to address social, emotional, and practical needs. Veterans may face distinct challenges during transition to civilian life, including reduced engagement with services and poorer mental health outcomes. This study evaluates an Armed Forces Community Social Prescribing Link Worker (AFC SPLW) service in England delivered by veterans employed as link workers to examine the model’s strengths, areas for improvement, and impacts.

**Methods:** Between November 2023 to August 2024, veterans’ demographic, wellbeing (Short Warwick Edinburgh Mental Wellbeing Scale-SWEMWBS) and loneliness (The UCLA 3-Item Loneliness Scale) data were collected at enrolment and discharge. Semi-structured interviews exploring experiences with the service were conducted with veterans, family members, civilian SPLWs and professionals within the AFC SPLWs’ networks. Quantitative data were analysed using descriptive and inferential statistics; qualitative data were analysed using reflexive thematic analysis.

**Results:** A total of 102 participants engaged with the service. Outcome data were available for a subset (n=24 for wellbeing) and qualitative interviews were conducted with 19 participants. Improvements in self-reported wellbeing scores were observed between enrolment and discharge from the service among participants with complete data. Qualitative analyses generated two subthemes: (1) The value of shared military experience in building trust and providing holistic support to veterans; and (2) The role of AFC SPLWs in enhancing access to specialist health, care, and third-sector services. These were integrated under an overarching theme of added value of lived military experience in veteran social prescribing.

**Conclusion:** The AFC SPLW model appeared to support engagement and facilitate access to services within a complex and fragmented support landscape., While observed improvements in wellbeing and positive service experiences were reported, these findings should be interpreted cautiously due to the observational design, absence of a comparator group, and substantial variation in data completeness. The results provide context-specific, indicative insights into a veteran-led social prescribing model and highlight the need for more robust and standardised evaluation designs.

## Introduction

Social prescribing (SP), or “community referral”, enables health and care professionals to connect individuals with non-clinical community services to address social, emotional and practical needs [1]. Prior to the COVID-19 pandemic, around 20% of general practitioner (GP) consultations were estimated to relate to such non-medical needs [2]. SP typically involves referrals to activities such as befriending, volunteering, physical activity, arts, or gardening [3], and has been increasingly adopted globally [4]. In England, SP has been embedded within the National Healthcare Service (NHS) infrastructure [5], with an estimated 9.4 million GP consultations discussing SP between 2019 and 2023, resulting in 5.5 million referrals [6].

Despite widespread adoption, evidence of effectiveness and cost-effectiveness of SP remains inconclusive. Researchers have called for clearer and better conceptualisation, standardised referral pathways, consistent outcome measurements, and more robust evaluation designs [3, 7–12]. Qualitative studies nevertheless suggest that SP may improve service user experiences, wellbeing and perceived access to support [7, 9, 13, 14]. Outcomes appear dependent on successful enrolment, sustained engagement, and continued participation in community activities, highlighting the importance of relational and contextual factors within SP pathways.

In the UK, the most common SP model involves “Link workers” or “Social Navigators”, who help develop personalised care plans and connect service users with community resources. SP programmes are predominantly delivered in primary care, for non-veterans [15].

While Armed Forces Community (AFC) members, particularly veterans, face similar challenges to those experienced by civilians such as housing instability, employment difficulties, financial insecurity and mental health concerns, their experiences are shaped by the cultural, occupational, and social norms of military service [16, 17]. There are several theories and frameworks explaining military-to-civilian transition (MCT), and what they have in common is an understanding that the MCT is a highly individual process taking place over time, which is determined by factors such as preparedness for the transition, being able to manage the disruption of their military identity, finding purpose, and being able to access services to support their post-military life [18, 19]. For many, transition to civilian life involves the loss of familiar support structures and uncertainty about where or how to seek help [20, 21]. These experiences may contribute to loneliness, mistrust, and delayed engagement with civilian health and support services [16, 17]. Social prescribing may be particularly relevant to veterans where service providers understand their psycho-socio-cultural needs and can facilitate trusted routes into support [22–28]. However, civilian link workers may lack the specific training or cultural competence required to support veterans effectively, and veterans themselves may be reluctant to engage with providers without lived military experience [29]. Despite increasing policy interest, few evaluations have examined SP models tailored specifically to veterans [30] representing a noteworthy evidence gap given national policies’ commitment to improve transition support and personalised care for this population [26].

To address this gap, a Demonstrator Pilot was launched across three sites in England: two rural counties in the South West (sites A and B), and a post-industrial county in the North East (site C), employing Armed Forces Community Social Prescribing Link Workers (AFC SPLWs) with lived experience as veterans or veteran family members. This peer-support model aimed to build trust, improve service navigation and tailor support to the AFC community needs. AFC SPLWs provided personalised care planning, advocacy and referrals, while supporting veteran awareness training and promoting the Royal College of General Practitioners (RCGP) ‘Veteran Friendly’ accreditation. Site locations are described in general geographic terms to preserve participant confidentiality. The Demonstrator was established through a partnership between the South-West Integrated Personalised Care Team and the Northumbria University Northern Hub for Veteran and Military Families’ Research with the aim of informing a scalable care model for veterans across the UK. This paper reports on the evaluation of the Demonstrator with two objectives: 1) to identify strengths and areas for improvement in the implementation of the AFC SPLW service; and 2) to assess observed changes in veterans’ health and wellbeing within a service evaluation context.

## Methods

### Ethical approval

Ethical approval was granted by Northumbria University Faculty Research Ethics Committee (reference number NU0427). All participants received written study information and provided written informed consent prior to taking part.

### Study design

This evaluation employed a parallel mixed methods design and was conducted between June 2023 and September 2024. Quantitative and qualitative data were collected concurrently and analysed separately, with findings integrated during interpretation to triangulate insights and enhance understanding of service implementation and observed outcomes within a service context (see Fig 1 for a timeline). Reporting of the qualitative components adhered to the Consolidated Criteria for Reporting Qualitative Research (S1 Appendix).

**Fig 1.**
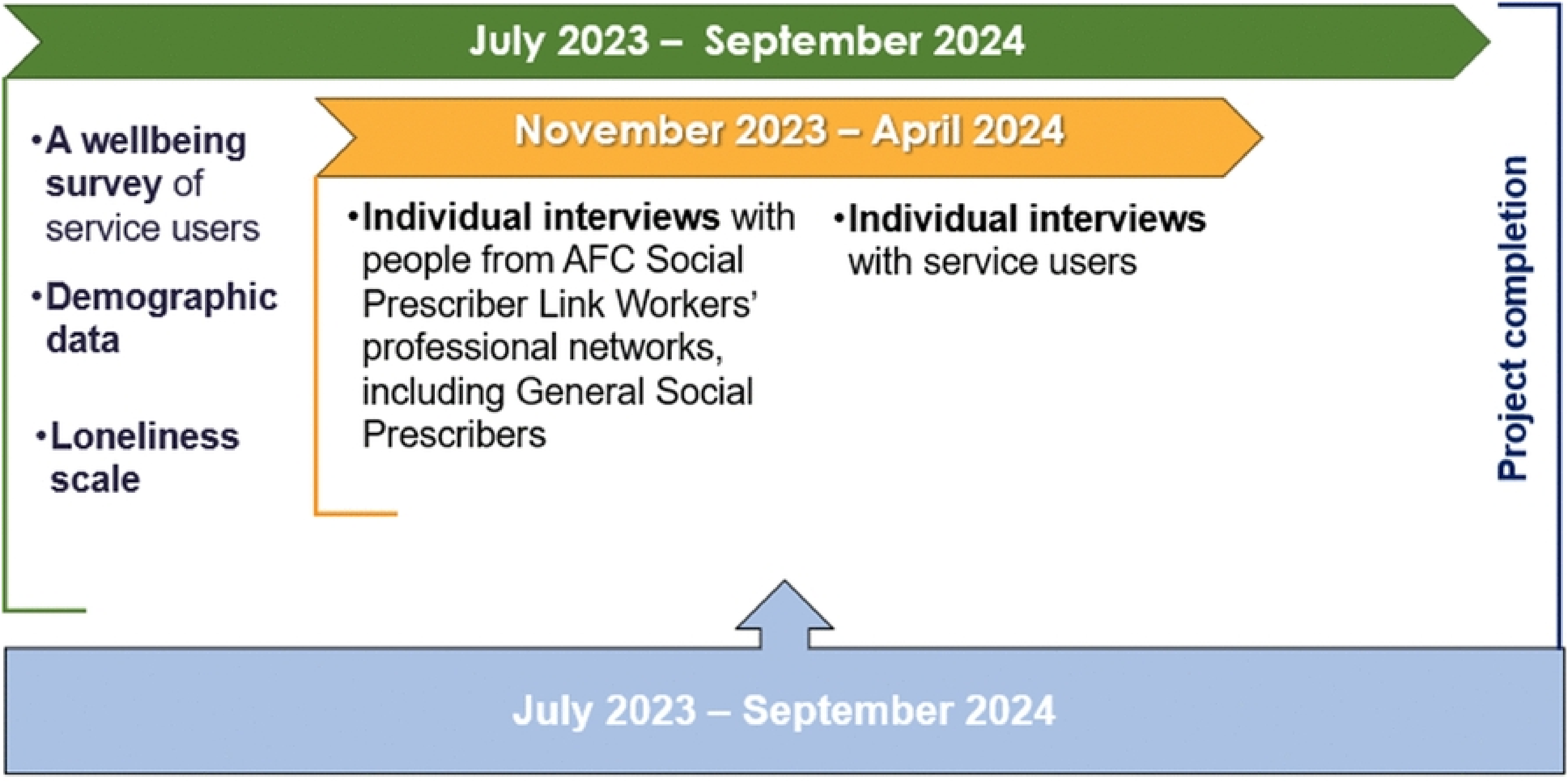
A simplified timeline of activities for the evaluation of the Demonstrator project. **Notes**. The green and yellow arrows at the top depict data collection periods, while the blue arrow depicts project duration.

### Participants and recruitment

Participants included veterans who accessed the AFC SPLW service, their family members, civilian SPLWs, and professionals within AFC SPLWs’ networks. Recruitment was facilitated in person by one AFC SPLW at each study site, who identified potentially eligible participants and provided study information. Interested individuals were then contacted directly by the research team by telephone or by email, after which they received an information sheet detailing the purpose of the evaluation, the procedures entailed in the interview and a written informed consent form, completed before participation. Participation was voluntary, and AFC SPLWs were not informed about who did or did not choose to take part. A purposive approach aimed to capture a range of perspectives relating to service engagement and delivery.

Recruitment was conducted in two rural counties in the South West (sites A and B), and a post-industrial county in the North East (site C) of England. However, due to site A’s early withdrawal from the Demonstrator (April 2024), qualitative interviews were conducted in sites B and C only. Recruitment for interviews started on November 1, 2023, and ended on April 17, 2024. Interviews took place between November 22, 2023, and April 30, 2024. The three sites differed in service delivery models and data recording practices, which limited the comparability of quantitative data across sites and the extent to which datasets could be combined for analysis. Interviews continued until no substantively new insights were being identified, and recruitment ceased alongside the end of the Demonstrator period. Civilian SPLWs and network professionals volunteered to provide additional perspectives on service delivery and impact. Collection of quantitative data by the AFC SPLWs started on November 1, 2023, and ended on August 15, 2024. The number of individuals who declined participation was not recorded.

### Measures and procedures

#### Quantitative Measures

Primary referral reasons and service use data were recorded by AFC SPLWs within routine service databases. As recording relied on practitioner judgement and service documentation practices, variability in how referral reasons were categorised is acknowledged as a limitation. At enrolment and discharge, veterans completed (1) The Short Warwick Edinburgh Mental Wellbeing Scale (SWEMWBS)[31, 32] to assess changes in mental wellbeing; and (2) The UCL 3-item Loneliness scale to assess perceived social isolation and connectedness [33]. The SWEMWBS consists of 7 positively worded statements with Likert scale response options ranging from 1 (none of the time) to 5 (all of the time), with higher scores indicating better wellbeing. The UCL Loneliness scale consists of three negatively worded statements with three response options (hardly ever, some of the time, often), with higher scores indicating more loneliness. A bespoke questionnaire captured demographic characteristics, service usage, referral pathways, satisfaction with the service, and perceived changes in wellbeing and daily functioning (S2 Appendix). Data were recorded in a secure NHS England database and made available to the research team by SPLWs.

#### Qualitative interviews

Semi-structured interviews explored experiences of the AFC SPLW service with veterans, family members, civilian SPLWs, and AFC SPLWs professionals. Interview questions were piloted with a service user and link worker, to ensure clarity and appropriateness. Feedback was collected on wording and response options, and minor adjustments were made before final implementation. The final topic guides (S3 and S4 Appendices) covered perceptions of service delivery, trust-building, accessibility and impact of the service. Interviews were conducted individually, mainly in person in community or health settings, and lasted approximately 60 minutes. In a small number of cases, a family member was present. Interviews were audio-recorded with consent, transcribed verbatim, anonymised, and supported by field and reflexive notes. Researcher reflexivity was embedded throughout data collection and analysis. For clarity, ‘professionals’ in this study refers to individuals within the wider AFC SPLW service network (e.g. healthcare providers, third-sector representatives, and service-linked practitioners), while AFC SPLWs and civilian SPLWs are referred to explicitly as distinct roles where relevant.

##### Research team and reflexivity

Semi-structured interviews were conducted primarily by JW (PhD, female research fellow), with a smaller number conducted by MS (PhD, RMHN, female associate professor). Both had prior experience in veteran-related research and service evaluation, and they were not involved in the delivery of the AFC SPLW service. MS has experience as an armed forces family member and a registered mental health nursing practitioner, but neither interviewer had a military background themselves. Both interviewers had prior experience in qualitative and mixed-methods research, including veteran-related research and service evaluation. Participants were informed about the independence of the researchers in conducting the evaluation. No prior relationship existed between the researchers and participants before recruitment. Researchers disclosed professional backgrounds, lack of military experience, and the purpose of the interviews. Reflexivity was supported through note-keeping and team discussions to acknowledge and challenge assumptions arising from prior work in health and social care research and to ensure interpretations remained grounded in participants’ accounts.

### Data analyses

Demographic and service use-related data were analysed using descriptive statistics. Change in SWEMWBS wellbeing scores between enrolment and discharge was examined using a paired-samples t-test in participants with complete data at both time points and reported as mean change with 95% confidence interval and Hedges’s g_av_[36]. No a-priori power calculation was conducted; instead, a post-hoc effect-size sensitivity analysis [34] was carried out. Loneliness data were described but not analysed inferentially due to low completion and unclear data collection points.

Qualitative data were analysed inductively, using reflexive thematic analysis, following Braun and Clarke’s six-step approach [35, 36]. Transcripts were managed and coded using Taguette, an open-source qualitative data analysis software supporting collaborative coding and iterative theme development. JW, MS, and AK (PGDip, female research assistant) independently coded a subset of transcripts before meeting regularly to discuss and refine the coding framework and initial interpretations. Themes were developed across the full dataset to explore their interrelationships and contribution to the overarching narrative. Participants were subsequently invited to comment on a summary of findings, supporting validation and clarification of interpretations. In line with reflexive thematic analysis, themes were developed as patterns of shared meaning organised around a central concept. We therefore present one overarching theme (the added value of lived military experience) with two sub-themes.

#### Data integration

Findings from quantitative and qualitative strands were integrated during interpretation to identify convergences and divergences across data sources (JW, LR). This integration informed a more comprehensive understanding of service implementation and its perceived impact and supported identification of implications for future service development and evaluation.

## Results

### Participant Characteristics

A total of 102 service users agreed to take part in the AFC SPLW service evaluation between November 1, 2023, and August 15, 2024, across sites A (n=29), B (n=29) and C (n=44) Outcome data were available for a subset of participants (n=24 for wellbeing). Qualitative interviews were conducted with 19 participants. Differences in delivery models and data collection practices across sites limit direct comparison and aggregation of findings. Most participants were over the age of 50 years (n=69, 70.4%), male (n=86, 87.8%), heterosexual (n=95, 96.9%), and white British (n=95, 96.9%). Over half had served in the Army (n=59, 60.2%) **Error! Reference source not found.**1).

**Table 1.** Participants characteristics and summaries of service usage by study sites.

|  | **Site A<br>n = 29<br>(28.4%)** | **Site B<br>n = 29<br>(28.4%)** | **Site C<br>n = 44<br>(43.1%)** | **Total<br>N = 102<br>(100%)** |
|---|---|---|---|---|
| **Age bands (years)** |  |  |  |  |
| Undisclosed |  |  | 1 (2.3) | 1 (1.0) |
| >30 |  |  | 2 (4.5) | 2 (2.0) |
| 30-40 | 4 (13.8) |  | 3 (6.8) | 7 (6.9) |
| 40-50 | 9 (31.0) | 2 (6.9) | 9 (20.5) | 20 (19.6) |
| 50+ | 16 (55.2) | 27 (93.1) | 29 (65.9) | 72 (70.6) |
| **Sex** |  |  |  |  |
| Undisclosed |  |  | 1 (2.3) | 1 (1.0) |
| Female | 3 (10.3) | 3 (10.3) | 6 (13.6) | 12 (11.8) |
| Male | 26 (89.7) | 26 (89.7) | 37 (84.1) | 89 (87.3) |
| **Sexual orientation** |  |  |  |  |
| Undisclosed |  | 1 (3.4) |  | 1 (1.0) |
| Homosexual |  |  |  |  |
| Heterosexual/Straight | 29 (100.0) | 28 (96.6) | 44 (100.0) | 101 (99.0) |
| **Ethnicity** |  |  |  |  |
| Undisclosed | 1 (3.4) | 2 (6.9) |  | 3 (2.9) |
| White - British | 28 (96.6) | 27 (93.1) | 44 (100.0) | 99 (97.1) |
| White - Irish |  |  |  |  |
| **Prior Military service** |  |  |  |  |
| Undisclosed |  |  | 2 (4.5) | 2 (2.0) |
| Army | 16 (55.2) | 17 (58.6) | 28 (63.6) | 61 (59.8) |
| Army Reserves | 1 (3.4) |  | 2 (4.5) | 3 (2.9) |
| No Military Service | 2 (6.9) | 2 (6.9) | 5 (11.4) | 9 (8.8) |
| Royal Air Force | 2 (6.9) | 3 (10.3) | 5 (11.4) | 10 (9.8) |
| Royal Marines | 3 (10.3) | 3 (10.3) | 1 (2.3) | 7 (6.9) |
| Royal Navy | 5 (17.2) | 4 (13.8) |  | 9 (8.8) |
| Territorial Army 1979-2014 |  |  | 1 (2.3) | 1 (1.0) |
| **Duration of service use** |  |  |  |  |
| Not recorded |  |  | 44 (100.0) | 44 (43.1) |
| 0 to 2 Weeks | 11 (37.9) | 1 (3.4) |  | 12 (11.8) |
| 2 to 4 Weeks | 9 (31.0) | 2 (6.9) |  | 11 (10.8) |
| Over 1 month | 1 (3.4) | 26 (89.7) |  | 27 (26.5) |
| Ongoing (not discharged) | 8 (27.6) |  |  | 8 (7.8) |
| **Number of contacts with the service user this month** |  |  |  |  |
| Not recorded |  |  | 5 (11.4) | 5 (4.9) |
| 0 - 2 | 8 (27.6) | 24 (82.8) | 6 (13.6) | 38 (37.3) |
| 2 - 4 | 16 (55.2) | 5 (17.2) | 6 (13.6) | 27 (26.5) |
| 4 - 6 | 4 (13.8) |  | 4 (9.1) | 8 (7.8) |
| 6 Plus | 1 (3.4) |  | 23 (52.3) | 24 (23.5) |

### Service referrals and use

Overall, 332 referrals were recorded for the 102 service users, with a median of 3 (SD= 2.70) and a range of 0-12 referrals per person. The most common referrals were to services categorised as social activities (25.6%), physical healthcare (23.5%), and mental health support (14.5%) (Fig 2). In Site C (n= 44), only primary and secondary referrals were recorded, likely underestimating the extent of support needed and provided. The limited diversity of the sample reflects the demographic profile of the UK veteran population and may limit transferability of findings to more diverse groups.

**Fig 2.**
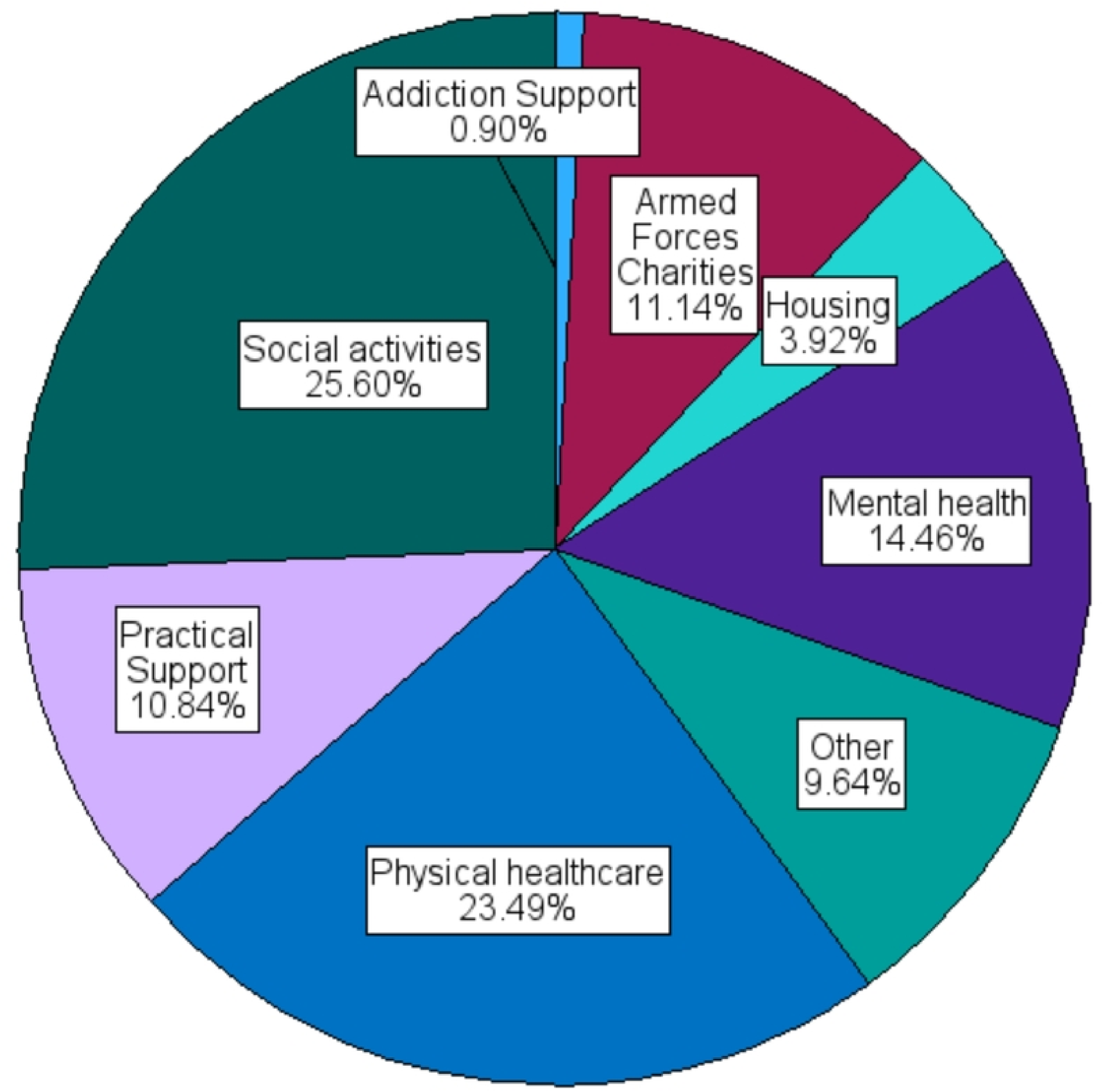
Services veterans were referred to, including the proportion of all referrals (N= 332). **Note. “**Mental health” includes Op Courage, community mental health team (CMHT) support, and other mental health services; “Social activities” include local neighborhood groups, social networks, adult learning classes, arts-based activities and groups, access to nature, and Veterans hub; “Addiction support” includes substance misuse, addiction, and gambling support; “Housing” includes Op Fortitude and other housing support; “Physical healthcare” includes the Veterans Trauma Network, Defense Medical Welfare Service, Op Restore, physical activity support, general practitioner or nurse assessment, ongoing treatment and support; “Practical support” includes debt management services, Citizens Advice, employment, domestic violence, and other practical support; “Armed Forces charities” include the British Legion, SSAFA, and other dedicated charities; “Other” services were undefined.

### Service evaluation

Completeness of quantitative outcome data varied substantially across sites, with no service evaluation data collected in Site C. This uneven contribution across sites limits comparability and introduces a risk of selection bias, meaning the findings primarily reflect the experiences of participants from sites with available evaluative data.

In sites A and B, most users agreed that they felt more in control of their own health and wellbeing (Site A: 82.8%, Site B: 79.3%), and better able to manage practical issues such as debt, housing, and mobility (Site A: 79.3%, Site B: 82.8%). Just over half of the service users reported increased physical activity (55.2% in sites A and B:), while others reported no change, potentially suggesting higher pre-existing activity levels or competing priorities. Satisfaction with the service was generally high with 47% of users reporting being somewhat or very satisfied, although moderate or neutral responses indicated scope for improvement (Table).

**Table 2.**
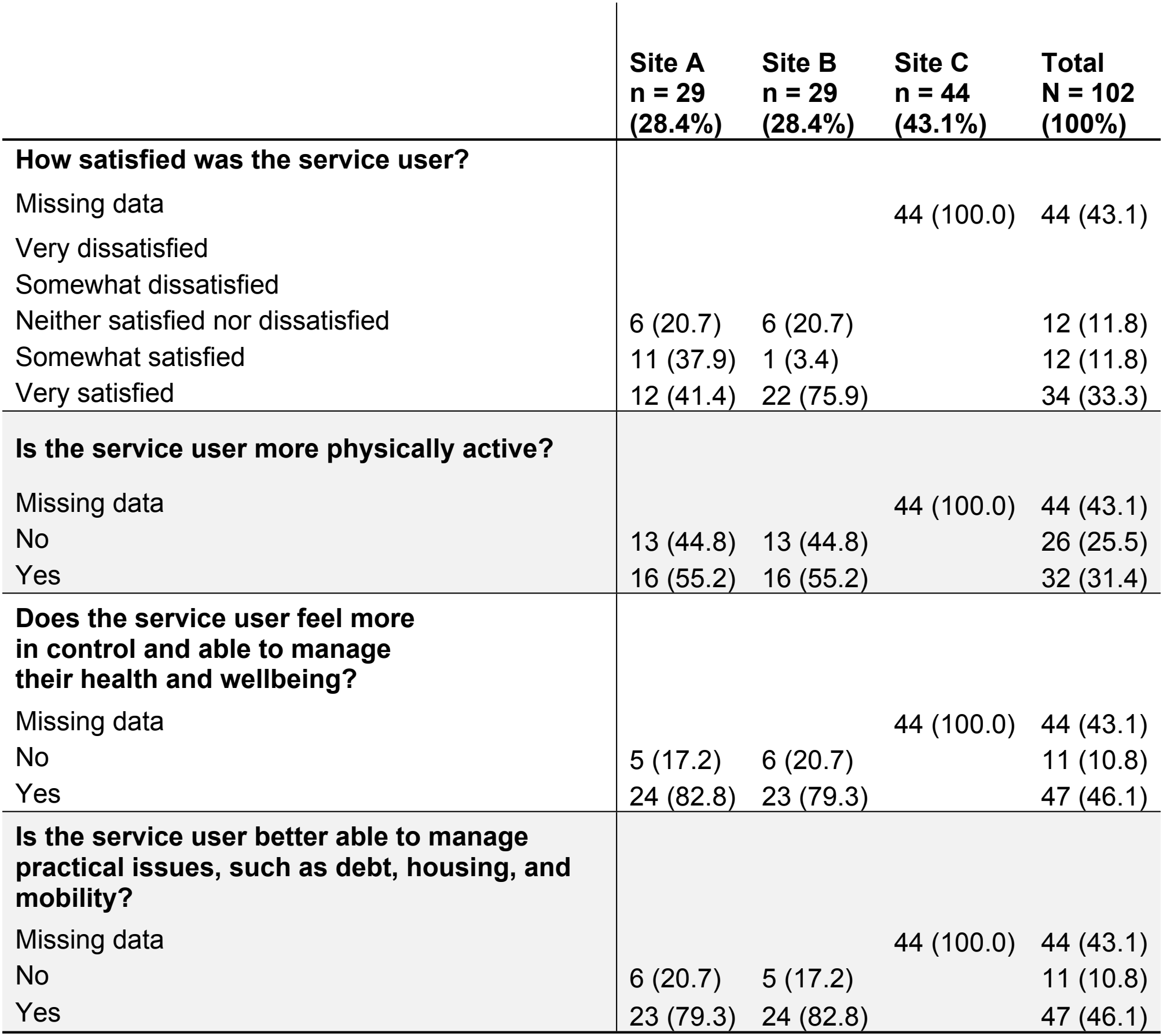
Service users’ responses to questions relating to service evaluation.

### Loneliness

The UCLA 3-Item Loneliness Scale was completed by 31.4% of all service users at the first visit and by 12.7% at the second visit, with variation across sites. Only the total scores (a sum of scores for the three questions) were provided for the Site C. No information about when the loneliness scale was filled in (initial or last appointment) was provided for 55.9% of the responses. Due to low completion rates and lack of information on data points and a considerable proportion of missing data, the results were not analysed further. The low uptake was attributed to the sensitive nature of the topic and timing of administration.

### Wellbeing

Wellbeing outcome data were available for a small subset of service users, with complete baseline and follow-up data for 24 participants, reflecting variation in data recording practices across sites and time points. Of the 102 participants, 17 (16.7%) had overall WEMWBS scores recorded at baseline only, no participants had scores at follow-up only, 61 (59.8%) did not have data for either time point. Raw scores from the 7-item SWEMWB scale were converted to metric scores [32]. Scores outside of the possible range (7-35) were considered invalid entries and removed in 2 cases. Difference scores (Visit 2-Visit 1) for the 24 participants with complete data (23.5%) were calculated and examined for outliers and symmetry using a boxplot, a histogram, and the Shapiro-Wilk test (W=0.94, df=24, p=0.191). A paired samples t-test indicated a statistically significant improvement in service users’ mental wellbeing from baseline (M=18.90, SD=4.30) to the time they left the service (22.73, SD=4.30), *t*(23)=8.51, p<0.001, 95% CI [2.89, 4.75]). The effect size is considered large (Hedges’s g_av_=0.88) [37]. A-priori power calculations were not conducted. An “effect-size sensitivity analysis” as referred to by Giner-Sorolla and colleagues [34] indicated that with a sample of 24 pairs with complete data, the study was powered to detect a minimum effect size of Hedges’ *g* = 0.578 at 80% power (α = .05, two-tailed). This is considered a medium-size effect. This effect size indicates a high probability of improvement within this sample; however, this estimate should be interpreted cautiously given the data limitations. Information on length of military service was not available, limiting exploration of its potential influence on outcomes.

### Qualitative evaluation of the AFC SPLW service

Nineteen semi-structured interviews were conducted between November 2023 and April 2024 with service users (3 from Site B, 6 from Site C,) and members of the AFC SPLWs’ professional networks (4 in Site B, 6 in Site C) including a representative of an Armed Forces charity, a caseworker for Armed Forces charity, an Armed Forces Champion from a governmental institution, an AFC advocate for a local health service, four general SPLWs, one GP practice-aligned mental health nurse, and one patient advisor.

#### Overarching theme: The added value of lived military experience in social prescribing for veterans

The overarching theme reflects how AFC SPLWs’ military background enhanced trust, cultural competence, and access to tailored support to fellow veterans. Professionals and service users recognised that the AFC SPLWs understood veterans’ issues, and they valued the AFC SPLWs’ wide network of contacts in veterans’ specialist support organisations. AFC SPLWs’ attributes that were highlighted included their understanding of military life, culture, language and humour, qualities, distinguishing the AFC SPLW model from civilian social prescribing.

##### Sub-theme 1: Social, emotional and practical support of service users by AFC Social Prescribing Link Workers facilitated by shared military background

Professionals and service users described AFC SPLWs as approachable, understanding and responsive Their familiarity with military life, culture, language and humour, were perceived as key to engaging military veterans and supporting their needs that extend beyond clinical or administrative issues, and fostered a sense of being heard, validated, and supported.

> *“I was in a mess, but she* [AFC SPLW] *was understanding and listened to my rant without interrupting or judging… The AFC SPLW made a huge impact on my mental health in a very short time*” (Service User 1).

The shared cultural identity fostered trust and facilitated openness, particularly around distress, trauma, or reluctance to access support:

> *“AFC SPLW obviously is ex forces himself. So, it always helps. He’s gone through similar things in different conflicts over the years but much of the same sort of things. We’ve got a lot in common in that regard…So very easy to talk”* (Service User 2).

Veterans described improvements in emotional wellbeing, reduced anxiety, increased social confidence, and practical assistance with housing, transport, and financial management. Some accounts highlighted experiences of suicidal ideation, with AFC SPLW’s support viewed as life-changing, when combined with referrals to specialist services like Op Courage.

> *“We don’t know how to thank the AFC SPLW enough…I felt very low, lost, a burden on my wife and family, angry, suicidal. Initial scepticism, but the AFC SPLW delivered. Now I feel pretty good”* (Service User 3).

Several participants contrasted their experience with the AFC SPLW service favourably against previous encounters with civilian services, which they felt lacked the cultural understanding and the trauma-informed approach needed to support veterans effectively.

Veterans described a range of triggers for accessing the service, including bereavement, family breakdown, mental health deterioration, and practical challenges such as inappropriate housing, poor transport, and difficulties navigating benefits systems or finance, noting that being treated with dignity and spoken to “in the same language” was key to building rapport and reducing reluctance to seek help. One described the service as a potential “life saver”:

> *“…if it hadn’t been for the AFC SPLW, I wouldn’t be here now…the service is a potential life saver”* (Service User 4).

Veterans also highlighted the importance of being treated with dignity and respect. The AFC SPLWs’ non-judgemental approach and ability to “speak the same language” were seen as critical to building trust and encouraging engagement.

##### Sub-theme 2: The role of AFC SPLWs in enhancing access to specialist health, care, and third sector services

Participants described personal, cultural and systemic barriers to accessing support, including stigma around help-seeking, limited knowledge of the AF-specific support landscape, and a fragmented system of provision. Shared identity and specialist knowledge were viewed as enabling quicker, more appropriate referral:

> *“I burst into tears…the* [civilian] *social prescriber said she was not really prepared for all the baggage that we carry and couldn’t take on my case, but she knew “someone who can.” She got in touch with the AFC SPLW and set it up for me”* (Service User 4).

Low visibility of veteran-specific provision was perceived a recurring challenge:

> *“…veterans don’t know the services are there for their use! ....why couldn’t they have adverts in papers or TV adverts to let people know?*” (Service User 4)

Healthcare professionals acknowledged that increased advertising could lead to higher demand, potentially overwhelming services with limited staffing. This tension highlights a persistent unmet need and the importance of strategic outreach and capacity planning. Professionals highlighted the value of AFC SPLWs’ networks and understanding of the Armed Forces support ecosystem:

> *“ I wasn’t aware of all the support that there was available for veterans… the AFC SPLW … also alerted us to the fact that with dementia, there’s something called Admiral Nurses, and there was one specifically for dementia for veterans.... So having somebody being able to alert you to everything is really useful”* (Professional 1).

Civilian SPLWs often felt underprepared to address complex or military-related mental health issues, preferring to refer veterans to the AFC SPLWs:

> *“Just knowing that he’d spoken to the right people, that it felt right, was a huge difference.*” (Professional 4).

Beyond direct support, AFC SPLWs also contributed to capacity building, delivering training and improving awareness of veteran needs across health and community services:

> *“I’d also say she (AFC SPLW) gave us some really useful training about …, the things you need to be aware of when dealing with a military veteran, which you might not have considered beforehand”* (Professional, 1).

Professionals described the AFC SPLWs’ as passionate, knowledgeable, and deeply connected to support networks:

> *“I maybe don’t have … much time to develop… and nurture the network as the AFC SPLW does, so I can tap into her network and…further networks from there. And from that point of view, the AFC SPLWs been invaluable”* (Professional 2).

Service users and professionals viewed the AFC SPLW service as filling a critical gap, offering culturally informed, specialist support that strengthened the responsiveness of the wider social prescribing ecosystem.

While the AFC SPLW model was viewed positively, participants raised considerations regarding sustainability and scalability. Some veterans encountered the service only by chance, suggesting a need for greater visibility; while professionals expressed concern that increased demand without additional staffing could undermine personalised support.

Questions were also raised regarding the role boundaries where veterans presented with complex mental health needs, highlighting the importance of clear referral pathways and integration with clinical services.

## Discussion

### Summary of key findings

This evaluation examined a novel social prescribing model within NHS England, delivered by veterans and designed specifically for those transitioning from, or with a history of service in the Armed Forces. The study identified strengths and areas for improvement in its implementation and impact, drawing on perspectives of service users and professionals within AFC SPLWs’ networks to provide a multi-layered understanding of its contribution within a complex and fragmented veteran support landscape. As one of the first mixed methods evaluation of this model, the findings indicate that lived experience link workers may foster trust, support engagement, and enhance navigation across health, care, and third sector systems where veterans reported previous disengagement or unmet need. Within a small subset of service users with complete outcome data, improvements in self-reported wellbeing scores were observed between enrolment and discharge. However, given the observational nature of the evaluation, the absence of a comparator group, and variation in data completeness across sites, these findings should be interpreted cautiously and cannot be attributed causally to the service.

The implications may extend beyond the Demonstrator sites, offering insights relevant to national personalised care policy and potentially transferable to international contexts, where identity, cultural translation, or trauma-informed practice shape engagement with services. Rigour was strengthened through reflexive analytical practice, collaborative coding, and participant feedback on findings. Findings also informed recommendations for future development and evaluation of the model (Table 3).

**Table 3.** A summary of recommendations supported by evidence from the evaluation reported here.

| **Recommendation** | **Actions** | **Evidence** | **Potential benefits** | **Other considerations** |
|---|---|---|---|---|
| **LEVERAGE SOCIAL PRESCRIBERS’ MILITARY EXPERIENCE IN THE PROVISION OF SPECIALIST VETERAN SOCIAL PRESCRIBING SERVICES** | **1a) Consider prioritising recruitment of Armed Forces Social Prescribing Link Workers** (AFC SPLWs), with lived military experience to support engagement and trust-building | Sharing a military background was seen as essential to the SPLW role by the interviewed veterans.<br>Civilian SPLWs often felt ill-equipped to support veterans, and they preferred to transfer them to the AFC SPLW service.<br>Most veterans who provided data were very or somewhat satisfied with the AFC SPLW service and felt more in control and able to manage their health and well-being after accessing the AFC SPLW service. Most also felt more physically active after receiving AFC SPLWs support.<br>Our limited data indicates that veterans’ mental wellbeing improved at discharge. | Lived military experience of social prescribers may support trust, engagement, and more timely access to appropriate services for some veterans. | Evidence of effectiveness is primarily qualitative, with limited quantitative outcome data. A formal economic and comparative evaluation would be required to determine cost-effectiveness and added value relative to civilian-led models. |
|  | **1b) Facilitate ongoing knowledge-sharing** between AFC and civilian SPLWs, and ongoing training provided by AFC SPLWs’ to their wider SPLW networks. | Professionals valued the AFC SPLWs’ specialist knowledge and access to services and military charities, which were unknown to them. | Increased awareness of the AFC SPLW service may enhance appropriateness and efficiency of referrals for veterans across the wider social prescribing system. | Requires partnership working, clarity of roles, and agreement on responsibility for organising and resourcing knowledge-sharing activities. An AFC SPLW could potentially be well suited for this role due to their existing veteran-specific and civilian networks. |
| **INCREASE AWARENESS, ACCESSIBILITY, AND INCLUSIVENESS OF THE AFC SPLW SERVICE AMONGST VETERANS (1/2)** | **2a) Consider targeted approaches to increase awareness of the AFC SPLW service:** Implement targeted media campaigns to ensure veterans are aware of the AFC SPLW service. Existing veteran networks and organisations can facilitate sharing information about the service. Support community events and veterans’ charities to foster a sense of community and belonging among veterans. | AFC SPLWs increased awareness of their services amongst veterans and civilian SPLWs, and garnered referrals, addressing the demand for their specialised support.<br>Veterans suggested increasing awareness through media channels including newspapers and television. | Improved awareness may increase access to specialist support, engagement with veteran services and charities.<br>Increase in veterans’ opportunities for appropriate health, care, and social inclusion and mental wellbeing. | Increased visibility may generate demand beyond current staffing capacity. Workforce planning and practitioner wellbeing support would be required to mitigate risk of overload or burnout<br>Additional support may need to be in place for AFC SPLWs, to help them safeguard their own wellbeing while supporting other veterans in potentially sensitive and difficult circumstances. |
|  | **2b) Develop inclusive outreach strategies for underserved populations:** Review outreach and engagement approaches to ensure relevance to veterans from minority ethnic backgrounds and local demographic profiles | 97.5% of veterans identified with white British ethnic background reflecting current national veteran demographic [20, 64]. However, a proportion of serving personnel identify with minority ethnic backgrounds. | May support equity of access and preparedness for demographic shifts within the veteran population.<br>Increased support for veterans from ethnic minorities could help prepare services for a potential shift in the demographic structure of veterans in the future. | Engagement and communication strategies may need to be developed to support under-served veteran populations now and in the future. |
| **INCREASE AWARENESS, ACCESSIBILITY, AND INCLUSIVENESS OF THE AFC SPLW SERVICE AMONGST VETERANS (2/2)** | **2c) Clarify and Streamline the referral process into veteran specific support:** Improve visibility of referral routes and incorporate Veteran Awareness training into Primary Care Social Prescribing Teams. | Veterans often reported encountering the service by chance. Civilian SPLWs reported limited awareness of veteran-specific services. Veterans were referred to an average of six services across more than 25 service types | Clearer referral pathways may support more efficient navigation of services, reduce unmet needs and improve appropriateness of support. | Implementation would require investment in training, coordination, and system-level buy-in. |

#### Navigating a fragmented landscape of veteran services

Veteran services in the UK are often described as fragmented and duplicative, and lacking strategic coherence [38, 39]. Within this context, the AFC SPLW service demonstrated the capacity to connect veterans with appropriate support by building bridges across health, care and third -sector systems. Participants valued AFC SPLWs’ specialist knowledge of veteran-specific pathways, funding schemes, and community organisations, which enabled timely and tailored support for those with multiple service-related needs.

These findings align with prior recommendations emphasising clearer navigation and culturally competent care for veterans [38, 40]. However, low visibility of the service was a recurring concern. Veterans frequently encountered AFC SPLWs through informal contacts rather than proactive outreach. While targeted promotion may improve reach, it may also increase demand beyond current capacity. Evidence suggests that short, focused campaigns can enhance awareness without overwhelming services [41] indicating that carefully planned and adequately resourced outreach strategies may be beneficial. Improving referral pathways and awareness among primary and secondary care providers may be essential to ensure that veterans who could benefit from AFC SPLWs are appropriately directed to the service. AFC SPLWs also delivered veteran awareness training to colleagues and partner services, which professionals found useful. However, the amount, content and uptake of this training were not systematically evaluated, so its contribution to referral quality cannot be assessed. Future evaluations should record training provision and examine whether it improves civilian practitioners’ confidence and referral appropriateness.

##### The value of lived military experience in providing social prescribing services to veterans

A central finding of this evaluation was the perceived value of lived military experience in delivering effective social prescribing for veterans. Participants consistently reported feeling understood and supported in ways they had not experienced with civilian professionals, echoing literature on cultural competence, peer support and trust in veteran care [16, 20, 39, 40, 42]. Veterans described the AFC SPLW service as a “safe space” where they could reflect, seek help, and reconnect with aspects of military identity and community that had been lost during their transition to civilian life. This reconnection was particularly important for those who had experienced sudden discharge due to ill health, a transition often marked by multiple losses [43].

In this evaluation, veterans’ narratives revealed a stark contrast between the resourcefulness and camaraderie of military life and the loneliness and vulnerability experienced post-service. While the Royal College of General Practitioners (RCGP) has introduced Veteran Friendly Accreditation to improve civilian practitioners’ understanding of military culture, uptake remains inconsistent. Several veterans in this study reported feeling understood for the first time through their contact with AFC SPLWs, suggesting that lived-experience roles may offer additional value alongside broader efforts to improve cultural competence within civilian services. Woodward and Jenkins [44] use the term “fictive kinship” to describe the strong emotional bonds between military personnel due to the perception that the performance of professional skills as a soldier is considered a collective and not an individual activity. They also noted that the military identity and relationships are maintained and kept alive over time, despite death or loss of communication. Fictive kinship may explain why veterans may hesitate to share their experience with anyone who had not undergone military training, or why they may not get the support they need from civilian SP services. In the study of Brewster, McWade, and Clark [29], one participant stated: “*it’s a different world, and unless you’ve actually done it, you can’t understand, and you can’t explain*” (p. 1993), underscoring the value of AFC SPLWs’ lived military experience in developing rapport with help-seeking veterans. However, research suggests that military identity and social connectedness may have protective as well as inhibitory effects on veterans’ wellbeing. While peer-support programmes and fostering social connections between veterans show promising results, adapting one’s perception of their military to a post-service/civilian identity may facilitate the transition by widening social connections outside of the relationships with people with the history of military service [19, 45, 46].

Research suggests SP is most effective when tailored, when users believe it will help, and when initial activities are facilitated by skilled practitioners [13]. Applied to veteran-specific SP, shared identity may strengthen connection, increase engagement, and support timely referrals to specialist services.

##### Loneliness and wellbeing of veterans

Veterans in this evaluation described feeling disconnected from both military and civilian communities, uncertain where to seek help and hesitant to engage with services, particularly those perceived as civilian. This sense of isolation was compounded by barriers such as stigma, low self-confidence, anxiety, hearing loss, and limited transport options. These barriers resonate with Wilkinson’s (2023) Health Needs Assessment in County Durham, where over half of veterans reported loneliness. Approximately 2.03 million people were reported to have previously served in the UK armed forces, national estimates suggest more than 370,000 veterans experience loneliness [47], a theme also recognised in wider literature [23, 48–51]. As noted by McDermott [52], loneliness among veterans may require tailored interventions reflecting their distinct cultural and service histories. The low completion of baseline and follow-up loneliness data in our sample measured by the UCL Loneliness scale prevented analyses of potential changes in feelings of loneliness between the first and the last service appointment. One of the definitions of loneliness is that it is the discrepancy between the relationships that a person desires and those that they have, characterised by feelings of emptiness and worthlessness [17]. Naughton-Doe and colleagues [53] discuss the ethical considerations of exploring loneliness in interviews, including using the UCLA scale to facilitate such discussions. They suggest that while using scales and avoiding mentioning loneliness directly may help people explore dimensions related to the perception of loneliness, using carefully constructed interview questions addressing loneliness directly may help engage participants emotionally in a more relational approach. Other researchers have found that experiences of loneliness are sometimes more implied than explicit in veterans’ stories [29]. The lived military experience of the SPLW could therefore be crucial in relating to and understanding veterans’ experiences of loneliness.

Participants also described how contact with the AFC SPLW helped them reconnect with veteran-specific groups, extend their social networks, and begin rebuilding a sense of belonging. Some viewed the service as a ‘lifeline’ during acute distress, consistent with evidence that veteran peer support may reduce suicide risk and encourage help-seeking [54].

Among participants with complete outcome data, we observed an improvement in veterans’ wellbeing between enrolment and discharge from the SPLW service. Even though the improvement of 3.83 points brings the veteran’s average wellbeing scores to below the general populations’ average (M= 23.5, SD= 3.9)[31], this change represents a clinically meaningful improvement in people with mental health difficulties [55], indicating a shift towards better wellbeing [56]. This is an important shift in the veteran population, who experience a higher prevalence of mental health difficulties compared with non-veteran civilians [31]. However, this finding should be considered provisional, as low completion rates, lack of item-level data available for verification, and variation in service-embedded data collection processes limit confidence in the magnitude and generalisability of the observed change.

Other studies evaluating the impact of SP on wellbeing using the short or the long form of the SWEMWB scale have reported substantial improvements in wellbeing, especially over a shorter period of time [57, 58]. Pescheny and colleagues [57] reported a 2.78 points increase in SWEMWB scores in their Luton SP programme involving Link Workers. Larger increases were observed in participants classified as not working compared to those working, in men compared to women, and in older adults (64-73 years) compared to younger adults (34-43 years) [59]. Elston and colleagues [60] evaluated the impact of a 12-week coaching SP programme delivered by Link Workers on 86 older people with multiple needs over a 12-month period. They reported 7.9 points increase in SWEMWB scores. The magnitude of wellbeing changes in our study are comparable with a recent preprint (not yet peer-reviewed) of a national analysis of UK data, showing an average increase of SWEMWB scores by 3.31 points (95% HDI: 3.26-3.37) between two measurements within 1-6 months. They are also notably similar to the study by Woodall et al. [61], who reported a change from average baseline wellbeing of 18.16 (SD = 6.03) to a follow-up score of 22.13 (SD = 5.8; 95% CI: 3.41 - 4.55) and a medium to large effect size (d = 0.75).

Nevertheless, the findings reported here and in other studies should be interpreted cautiously due to the potential bias stemming from relatively low completion rates in SP programmes, lack of comparison group in the studies, potential selection bias, and challenges related with data collection by Link Workers in challenging healthcare contexts [58, 62, 63]. In the present evaluation, only total scores calculated by SPLWs were shared with the researchers, limiting opportunities for data verification. Limited granularity of data (e.g. age categories provided instead of exact age) and the homogeneity of the overall sample typical for the veteran population in the UK prevented further analyses of scores or comparisons between completers and non-completers by demographic characteristics.

Overall, AFC SPLWs’ ability to provide empathetic, informed, and timely support was seen as important in addressing loneliness and promoting wellbeing, particularly through facilitating access to veteran-specific services and community connections. Taken together, these findings can be interpreted as indicative signals of potential benefit, which underline the need for future evaluations using more standardised data collection procedures and more robust comparative designs. These findings suggest the need for policy approaches that recognise the cultural context of veteran help-seeking and embed lived-experience roles within personalised care pathways.

## Strengths and Limitations

This evaluation contributes to a limited evidence base on veteran-led social prescribing. The mixed methods design enabled evaluation of the service’s strengths, challenges, and impact. The inclusion of both service users and professionals from the AFC SPLWs’ networks allowed for a multi-perspective analysis. The evaluation also highlighted the AFC SPLWs’ role in system navigation and professional development, demonstrating their capacity to enhance service coordination and build workforce capability.

The study has several limitations. Quantitative data collection varied across sites, with one site contributing no evaluative data and low completion rates for wellbeing and loneliness measures at other sites, increasing the risk of selection bias and limiting statistical inference and generalisability within the veteran population. Data were collected within a service delivery context and, in part, by AFC SPLWs, which may have introduced observer and reporting biases, including social desirability effects. While such arrangements are common in applied service evaluations, they require cautious interpretation of both quantitative outcomes and qualitative accounts.

The qualitative sample, though diverse in professional perspectives, was limited in size and geography. The evaluation did not assess long-term outcomes or sustainability, and the service’s low visibility was both a reported challenge and a limitation in recruitment. Greater involvement of SPLWs in the planning of data collection procedures, alongside clearer separation between service delivery and evaluation roles, may help improve data quality and feasibility within service contexts. Future evaluations would benefit from more standardised outcome measurement procedures and the inclusion of comparator or longitudinal designs. Despite these limitations, the evaluation provides instructive insights into the design, delivery, and impact of a veteran-led social prescribing model. It offers a foundation for future research and service development, particularly in relation to scaling, sustainability, and integration within broader health and care systems.

## Conclusions

The AFC SPLW demonstrator illustrates how embedding lived experience within social prescribing can foster engagement, enhance relational approaches, and enable culturally informed interactions with veterans. In a fragmented landscape of unmet need, the model offers a relational and responsive form of personalised care that aligns with the priorities of many veterans and their families. This evaluation provides cautious, context-specific insights into a veteran-led social prescribing model operating within service constraints. While perceived benefits and improvements in self-reported wellbeing were observed among a subset of participants, the findings are best interpreted as indicative signals of potential benefit rather than evidence of causal effectiveness. Taken together, the evidence presented here indicates value in continued development and thoughtful adoption of lived-experience approaches within personalised care, alongside rigorous evaluation of their sustainability, mechanisms, and longer-term impact.

## Data Availability

Anonymised quantitative data are available in the FigShare repository (DOI: 10.25398/rd.northumbria.33270795). Due to the qualitative and context-specific nature of the interview data, full transcripts cannot be shared publicly as participants may be identifiable even after anonymisation. The study received ethical approval on the basis that only de-identified excerpts would be shared externally. Anonymised excerpts sufficient to evidence the analytical claims made in this manuscript are available from the on reasonable request and subject to a data sharing agreement consistent with institutional and ethical requirements.

## Acknowledgements

The authors would like to thank the military veterans and their families, the health and social care professionals, and volunteers who have shared their views and experiences of the Armed Forces Community Social Prescribing Link Worker Service. Their contribution was fundamental to this evaluation. We would also like to thank Liza Jarvis (Female Veterans Transformation Programme Lead, The Women’s Royal Army Corps Association), NHS South-West Personalised Care Team, Armed Forces Covenant Trust, Durham Dales Health Federation, AFC Social Prescribing Link Workers Chris Cowley, Lizzie Kingsbury, Marc Walsh Lori Boul (Visiting Scholar, Northumbria University), and Alexandra Kirton (Research Fellow, Northumbria University) for their contributions to this work.

## Rights Retention Statement

For the purposes of open access, the authors have applied a Creative Commons Attribution (CC BY) licence to any Author Accepted Manuscript version arising from this submission.

## Supporting information

**S1. Appendix. Consolidated Criteria for Reporting Qualitative Research (COREQ) checklist.**

**S2. Appendix. A summary of information included in a service user questionnaire.**

**S3. Appendix. Interview topic guide for veterans / ex-forces service users**

**S4. Appendices. Interview topic guide for professionals from AFC SPLWs’ professional networks.**

